# Multiple instance visual bottlenecking for colonoscopy image-sequence vision-language diagnosis

**DOI:** 10.64898/2026.11.29.26369229

**Authors:** Tong Wu, Zhenxing Cheng, Weijia Zhai

**Author notes:** Correspondence: Zhenxing Cheng, Department of Gastroenterology, First Affiliated Hospital of Anhui Medical University, Hefei 230022, China.

## Abstract

**Background:** Colonoscopy examinations produce image sequences with substantial redundant visual information, which can challenge sequence-level diagnosis and structured report generation. A visual selection step before language-model inference may help reduce redundant input while preserving diagnostic evidence.

**Methods:** We performed a retrospective evaluation of a colonoscopy image-sequence vision-language framework incorporating a dual-stream multiple instance learning (MIL) visual bottleneck. The framework was evaluated for benign/malignant classification, structured report-generation computational metrics across vision-language model (VLM) backbones and evaluation datasets, and runtime and memory endpoints.

**Results:** Compared with frame sampling, MIL increased AUC from 0.838 to 0.914 and average precision from 0.573 to 0.757. False positives decreased from 843 to 513, true positives increased from 544 to 578, and false negatives decreased from 172 to 138. MIL and MIL with supervised fine-tuning showed distinct computational text-generation patterns across VLM backbones and evaluation datasets. Peak memory decreased from 29.61 (1.44) GB to 25.63 (1.31) GB, and inference time decreased from 25.46 (6.25) s to 7.04 (1.63) s.

**Conclusions:** MIL-based visual bottlenecking may provide a useful strategy for colonoscopy sequence-level vision-language modeling. Clinical translation requires protocol-complete external validation and expert assessment of generated reports.

## Introduction

Colorectal cancer remains a major contributor to global cancer incidence and mortality, and its projected burden underscores the importance of effective screening and early diagnostic evaluation.^1,2^ Colonoscopy is central to this clinical pathway because it permits direct mucosal inspection, biopsy, optical characterization, and removal of suspicious lesions during the same procedure.^3^ The quality of endoscopic lesion recognition is clinically consequential: higher adenoma detection rates have been associated with lower subsequent colorectal cancer risk and mortality.^4^ Beyond detecting a visible abnormality, colonoscopy-based assessment requires clinically interpretable description of lesion morphology, location, and features related to malignant potential. Standardized endoscopic classifications and reporting terminology, including morphology-oriented systems and structured endoscopy vocabularies, were developed to improve consistency in such descriptions.^5,6^ Thus, colonoscopy creates an image-rich diagnostic setting in which visual evidence, benign/malignant assessment, and structured reporting are tightly connected.

A colonoscopy examination is better understood as an image sequence than as a single representative frame. During withdrawal and lesion inspection, many frames may show repeated views, normal mucosa, bowel lumen, residual debris, motion blur, specular reflection, or transitional camera movement, whereas diagnostically informative lesion evidence may occupy only a limited portion of the visual stream. This creates a mismatch between the amount of visual data captured and the subset of visual evidence needed for classification or reporting. For sequence-level benign/malignant assessment, a model must integrate evidence across frames without allowing redundant or non-lesion views to dominate the representation. For structured report generation, the same redundancy can increase the burden of selecting which visual observations should be translated into clinically meaningful text. It may also make output less stable if the language model receives visually repetitive or weakly relevant context. These issues become more prominent when the task moves from isolated polyp detection toward examination-level diagnosis and report generation.

Artificial-intelligence methods have improved several components of colonoscopy image analysis. Deep-learning systems have been developed for real-time detection and localization of polyps in colonoscopy images and videos,^7,8^ and randomized trials have shown that computer-aided detection can increase polyp or adenoma detection during colonoscopy.^9,10^ Other systems have focused on optical diagnosis and histology-oriented assessment of diminutive polyps.^11^ These studies establish the feasibility and clinical relevance of automated visual assistance in colonoscopy, but many approaches remain centered on frame-level detection, lesion localization, or visual classification. Video-oriented work has also shown that colonoscopy streams contain non-polyp categories and practical real-time constraints that are not captured by single-image benchmarks.^12^ Consequently, a system intended for sequence-level diagnosis and structured reporting must address not only whether a lesion is visible, but also which frames or visual features should be carried forward for downstream reasoning. This need is methodological as well as practical, because redundant visual input can affect both model efficiency and generated report content.

Medical vision-language models offer a possible route from visual evidence to diagnostic language. Recent work on generalist medical artificial intelligence and biomedical multimodal models has shown that medical images, text, and task instructions can be encoded within shared model frameworks,^13,14^ and biomedical vision-language assistants have further illustrated the potential of adapting multimodal models to medical imagery and question answering.^15^ In medical imaging, report-generation models have demonstrated that diagnostic text can be generated from imaging inputs.^16^ However, colonoscopy sequences raise a particular challenge for vision-language inference. Visual Transformers represent images as patch tokens, so multiple frames can rapidly expand the visual context presented to a language model.^17^ Long or redundant visual input may increase computational cost and may introduce weakly informative context into generation. In addition, conventional report-generation metrics are imperfect proxies for clinical adequacy: lexical or semantic overlap does not guarantee factual correctness, diagnostic completeness, or appropriate clinical interpretation.^18^ Efficient and clinically cautious report generation therefore requires attention to both visual input selection and metric interpretation.

A visual information bottleneck provides a principled way to reduce redundant visual context before vision-language inference. In general vision-language modeling, compact query or token-selection mechanisms have been used to bridge visual encoders and language models, reducing the amount of visual information passed forward while preserving task-relevant content.^19,20^ Multiple instance learning is particularly well suited to colonoscopy sequences because an examination-level label can be learned from a bag of frame– or feature-level instances when only some instances contain diagnostic evidence.^21^ Dual-stream MIL extends this idea by combining critical-instance identification with bag-level aggregation, allowing the model to emphasize informative visual instances while retaining sequence context.^22^ In this study, we evaluated a colonoscopy image-sequence vision-language diagnostic framework based on a dual-stream MIL visual information bottleneck. The evaluation examined whether MIL-based visual selection could support benign/malignant classification, structured report-generation metrics, cross-dataset metric patterns, and runtime and memory endpoints in a retrospective setting. This framing places visual selection before language generation and treats diagnostic classification, generated-report metrics, and computational efficiency as related but distinct evaluation targets.

## Methods

### Study design and evaluation datasets

This study was designed as a retrospective evaluation of a colonoscopy image-sequence vision-language framework for benign/malignant classification and structured report generation. The visual input for each evaluation unit was a colonoscopy image sequence, allowing the framework to operate on examination-level visual information rather than on an isolated single frame.

Two task families were evaluated. The first task assessed benign/malignant classification from colonoscopy image sequences. The second task assessed structured report generation using computational text-generation endpoints. Frame sampling (Sampling) and MIL were the primary strategies for classification and efficiency comparisons, whereas MIL+SFT was included for report-generation endpoints.

De-identified colonoscopy image sequences were contributed by three centres and organised into three predefined evaluation datasets. Anyi denotes the internal evaluation setting and comprises data from the First Affiliated Hospital of Anhui Medical University; Jimin denotes an external evaluation setting and comprises data from the First Affiliated Hospital of University of Science and Technology of China (Anhui Provincial Hospital); and Hefei denotes an external screening-enriched evaluation setting and comprises data from Hefei High-Tech Cardiovascular Hospital. Eligible patients were 18 to 90 years of age and had undergone colonoscopy at one of these centres. The dataset labels were retained throughout the analysis to organise internal and external evaluation patterns while avoiding assumptions about broader clinical generalizability.

The study was led by Anhui Medical University and was approved by the Medical Research Ethics Committee of the First Affiliated Hospital of University of Science and Technology of China (Anhui Provincial Hospital) (approval no. 2025KY580; approved 26 November 2025). This approval covered the retrospective secondary use of the de-identified colonoscopy image data contributed by all three participating centres. The study involved no prospective patient recruitment, no intervention, and no biospecimen collection, and was conducted in accordance with the Declaration of Helsinki (as revised in 2013). Written informed consent was obtained from all participants in accordance with the approved protocol.

### Colonoscopy sequence preprocessing

Each evaluation unit consisted of a sequence of colonoscopy frames. Preprocessing was applied at the frame level before sequence-level aggregation so that all frames entered the visual feature extraction stage in a consistent numerical format.

Each frame was resized to 224 x 224 pixels. Pixel values were rescaled to the [0, 1] interval and then standardized channel-wise using ImageNet normalization constants. For channel *c*, the standardized value was computed as:

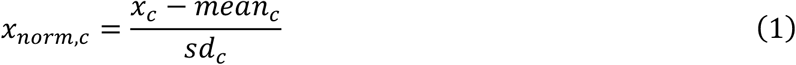

where *x_c_* denotes the intensity of channel *c* after rescaling, and *mean_c_* and *sd_c_* denote the corresponding channel-wise normalization constants. This deterministic preprocessing path was used during inference to ensure that repeated evaluation of the same image sequence produced the same model input.

During training, image-level augmentation was applied to improve robustness to routine variation in colonoscopy appearance. The augmentation operations included color jitter with brightness and contrast perturbation and random horizontal and vertical flips. These augmentation operations were restricted to training and were not applied during inference.

### End-to-end diagnostic architecture

The diagnostic framework was organized as a sequence-to-report pipeline. A colonoscopy image sequence first underwent deterministic frame-level preprocessing, after which an endoscopic visual feature extractor encoded each frame into a representation suitable for sequence-level modeling.

The frame-level representations were assembled into a sequence-level feature representation and passed to a multiple instance learning module. This module selected or compressed diagnostically informative visual evidence from the sequence, thereby producing a compact visual representation for downstream inference.

The selected visual evidence was converted into a compact input for the vision-language model. The inference stage generated two related outputs: a benign/malignant diagnostic classification and a structured clinical report containing lesion-oriented descriptive fields. The overall sequence-to-report workflow, including preprocessing, visual selection, vision-language inference, and result formatting, is shown in Figure 1.

**Figure 1.**
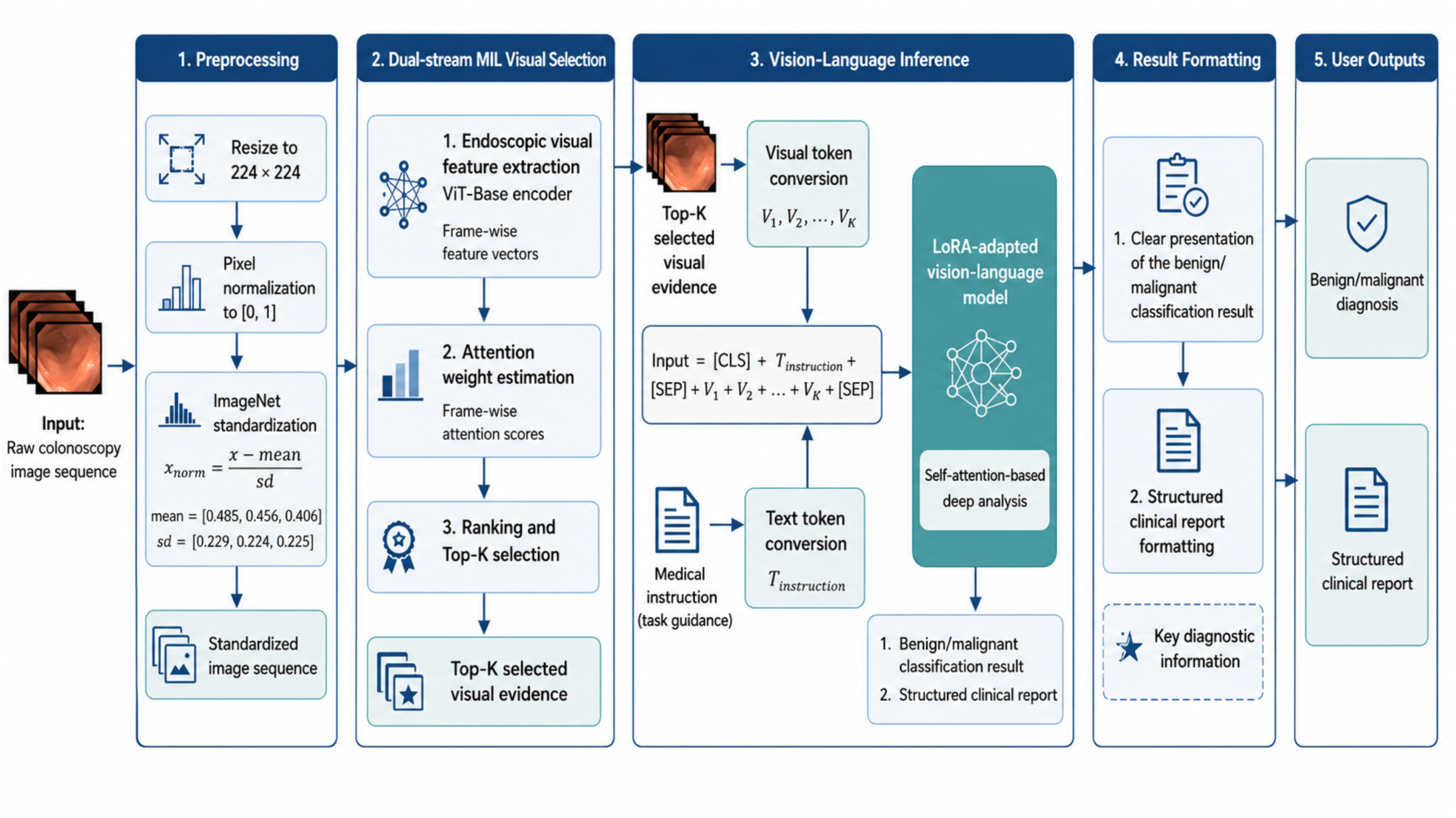
End-to-end workflow of the colonoscopy image-sequence vision-language diagnosis framework. The framework processes raw colonoscopy image sequences through frame-level preprocessing, MIL-based visual selection, compact vision-language inference, and structured result formatting. The final outputs include benign/malignant diagnosis and a structured clinical report.

Although classification and report generation shared the same visual evidence-selection framework, their evaluation endpoints were considered separately. Classification was assessed with diagnostic performance metrics, whereas report generation was assessed with computational text-generation metrics.

### Endoscopic visual feature extraction

The preprocessed colonoscopy image sequence was encoded with an endoscopy-oriented visual Transformer feature extractor. For an evaluation unit containing *N* frames, the input sequence was denoted as:

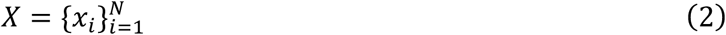

where *x_i_* represents the *i*th preprocessed frame. Feature extraction was performed frame-wise so that each image contributed an instance-level visual representation before sequence-level aggregation.

The visual backbone followed a ViT-Base configuration adapted for endoscopic imagery.^17^ Each 224 x 224 input frame was divided into non-overlapping 16 x 16 patches, yielding a 14 x 14 patch grid before Transformer encoding. The resulting frame-level representation was denoted as:

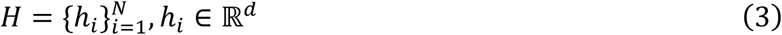

where ℎ*_i_* is the feature representation for frame *i* and *d* denotes the feature dimension. In the implemented ViT-Base setting, *d* was 768. This representation provided a common feature space for downstream multiple instance learning and classification.

To adapt the pretrained endoscopic representation to the colonoscopy diagnosis task while limiting unnecessary parameter updates, a differential fine-tuning strategy was used. The lower Transformer blocks were kept frozen, whereas the upper Transformer blocks and normalization layers were fine-tuned. This strategy retained low-level endoscopic visual representations while allowing task-specific adjustment of higher-level features.

### Dual-stream MIL visual bottleneck

The colonoscopy image sequence was modeled as a multiple instance learning bag, with individual frames or frame-derived features treated as instances.^21^ This formulation is appropriate for sequence-level diagnosis because diagnostically informative evidence may be concentrated in only a subset of frames, whereas many frames may contain redundant background, motion artifact, or non-lesion views. The dual-stream MIL visual bottleneck is illustrated in Figure 2.

**Figure 2.**
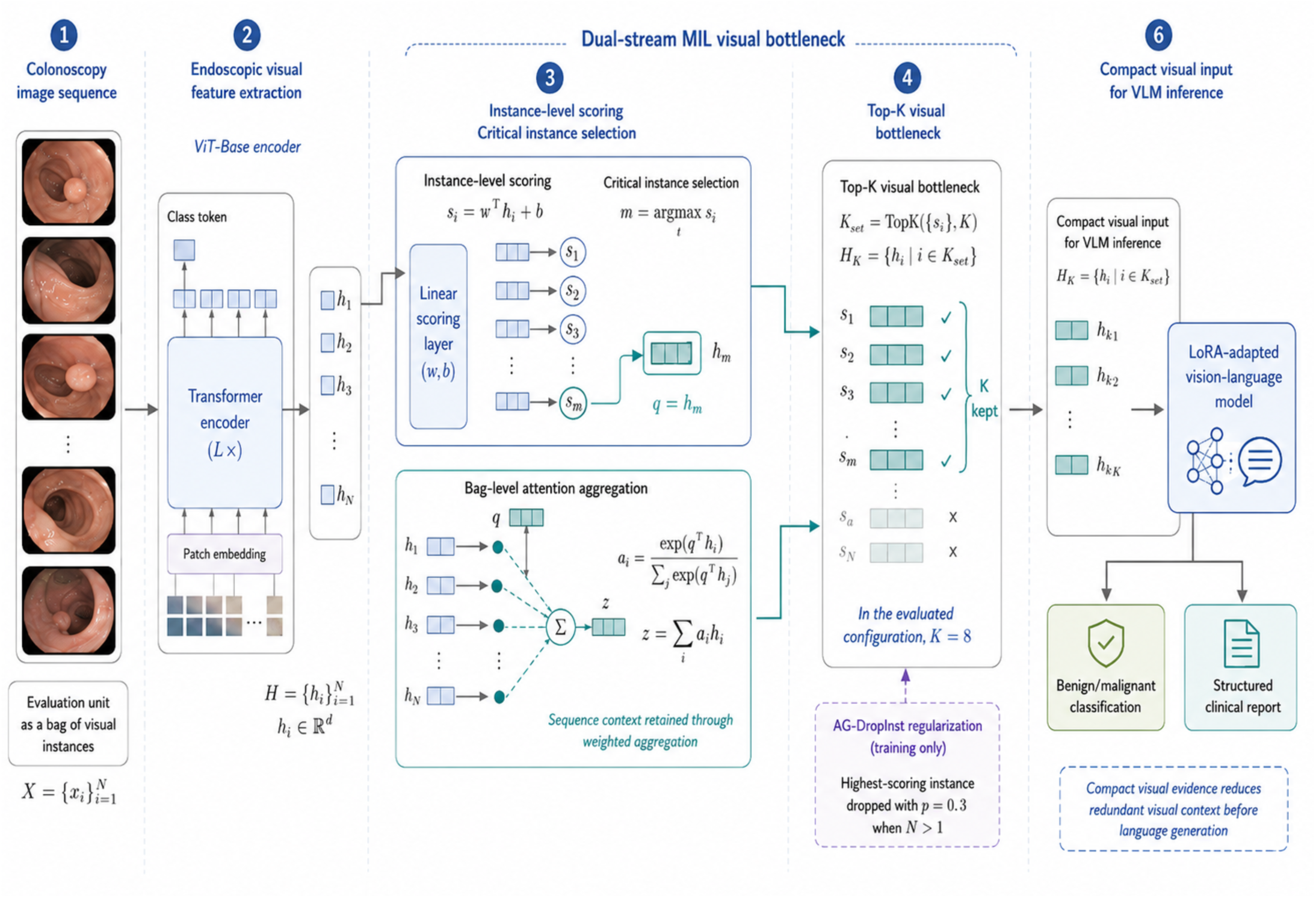
Dual-stream MIL visual bottleneck for compact visual evidence selection. Colonoscopy image sequences are modeled as bags of frame-level visual instances. Instance-level scoring identifies a critical instance, while bag-level attention aggregation retains sequence context. Top-K retention forms a compact visual input for VLM inference, with AG-DropInst used as a training-time regularization strategy.

For each instance feature ℎ*_i_*, an instance-level diagnostic score was computed as:

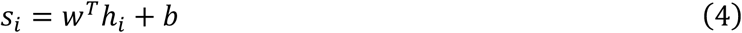

where *w* and *b* denote the learnable parameters of the instance scoring layer. The highest-scoring instance was identified as the critical instance:

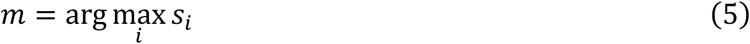

The feature of the critical instance was then used as a query for attention-based sequence aggregation:

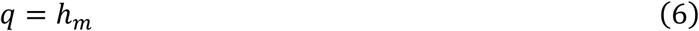

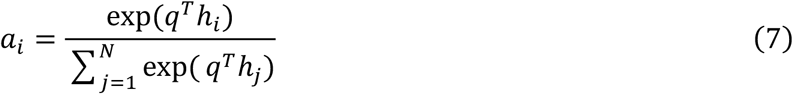

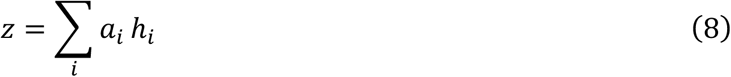

where *a_i_* denotes the attention weight for instance *i* and *z* denotes the aggregated sequence-level representation. This dual-stream design follows the principle of combining instance-level scoring with bag–level aggregation, allowing the model to retain sequence context while emphasizing the most informative visual evidence.^22^

During training, AG-DropInst was used as an instance-level regularization step. When a sequence contained more than one frame, the highest-scoring instance feature was temporarily dropped with probability 0.3 before aggregation or selection. This encouraged the model to learn from secondary informative frames rather than relying exclusively on a single dominant image feature.

For vision-language inference, the MIL scores were also used to select a compact subset of visual evidence. The Top-K index set and corresponding selected features were defined as:

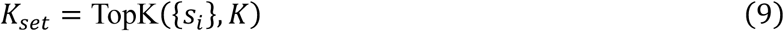

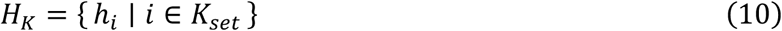

In the evaluated configuration, the retained feature count was *K* = 8. This Top-K step served as a visual information bottleneck, reducing redundant visual context before conversion into compact VLM-compatible visual input while preserving the highest-scoring sequence evidence for downstream inference.

### Vision-language inference for structured reporting

The MIL-selected features were converted into compact visual input for the vision-language model, consistent with multimodal architectures that bridge visual encoders and language models through compact visual representations.^15,19^ Instead of passing the full colonoscopy sequence into the language model, the inference stage used the selected visual evidence as a condensed representation of the examination-level image sequence.

The VLM received the compact visual input together with a task instruction describing the expected diagnostic output. The instruction specified the need for benign/malignant assessment and structured report generation, but the manuscript reports the instruction at the task level rather than as a prompt template.

The inference output consisted of a benign/malignant diagnostic label and a structured report with lesion-oriented descriptive fields. The structured report contained lesion-oriented descriptors relevant to the reporting task, such as location, morphology, and classification-related descriptors when these were included in the task definition. This image-to-text formulation is aligned with prior medical report-generation work.^16^ These outputs were generated from the same MIL-selected visual evidence, but classification performance and report-generation quality were evaluated as separate endpoint families.

For report-generation experiments, supervised fine-tuning was evaluated after MIL-based visual input selection, and LoRA was used for parameter-efficient adaptation of the VLM.^23^ The resulting text-generation measurements were interpreted as computational endpoints and were not treated as substitutes for expert clinical review.

### Model training protocol

Binary classification training used dynamic positive weighting to account for class imbalance in the benign/malignant task. The positive class weight was computed from the numbers of negative and positive training labels:

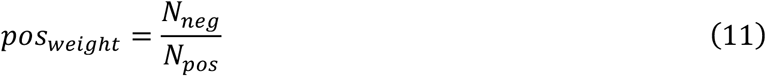

The weighted binary cross-entropy objective was expressed as:

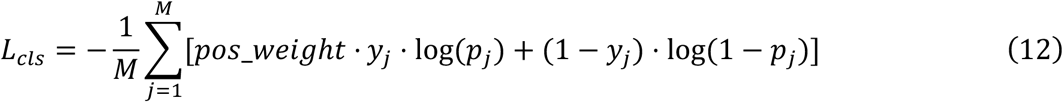

where *M* denotes the batch size, *y*_j_ denotes the binary label for evaluation unit *j*, and *p*_j_ denotes the predicted probability after sigmoid transformation. The positive weighting increased the contribution of positive labels during optimization without changing the inference-time decision framework.

Model optimization used AdamW with differential learning rates across parameter groups. The fine-tuned visual backbone parameters used a learning rate of 1e-5, whereas the MIL and classification heads used a learning rate of 3e-4. A cosine annealing schedule was applied over 80 training epochs. Training-time color jitter, random horizontal and vertical flips, and AG-DropInst regularization were used only during optimization.

The comparison framework included Sampling, MIL, and MIL+SFT strategies. Sampling provided the reference frame-sampling strategy, MIL evaluated the visual bottleneck without supervised VLM fine-tuning, and MIL+SFT evaluated supervised fine-tuning after MIL-based input selection for report-generation endpoints. The comparison strategies and endpoint families are summarized in Table 1.

**Table 1.** Evaluation framework and model comparison strategies.

| **Strategy** | **Visual evidence used for inference** | **Model adaptation** | **Endpoint families evaluated** |
|---|---|---|---|
| Frame sampling | Sampled colonoscopy frames without MIL-based visual selection | No MIL-based visual bottleneck | Classification; report generation; efficiency |
| MIL visual bottleneck | MIL-selected compact visual evidence from the image sequence | Dual-stream MIL visual selection before VLM inference | Classification; report generation; efficiency |
| MIL+SFT | MIL-selected compact visual evidence | Supervised fine-tuning after MIL-based visual selection | Report generation |

*Note: MIL+SFT was evaluated for computational report-generation endpoints; classification and efficiency comparisons focused on frame sampling and MIL.*

### Evaluation endpoints

Classification performance was evaluated with threshold-independent and threshold-dependent endpoints. The threshold-independent endpoints included the area under the receiver operating characteristic curve and average precision. Threshold-dependent endpoints included confusion-matrix entries, sensitivity or recall, precision, F1 score, and accuracy where applicable.

Structured report generation was evaluated using computational text-generation endpoints. Entropy was used to summarize distributional uncertainty in generated text, cosine similarity to quantify semantic alignment with reference text, BLEU and ROUGE-L to measure lexical and sequence overlap, and diversity to describe variation in generated language. These metrics were interpreted as computational measures of generated text and not as replacements for expert review of clinical correctness.^18^

Efficiency was evaluated with peak memory and inference time. These endpoints were used to compare the computational behavior of frame sampling and MIL under the tested configuration. Classification, report-generation, and efficiency endpoints were interpreted as distinct endpoint families because they address diagnostic discrimination, generated-report behavior, and computational burden, respectively. Evaluation endpoints and interpretation scope are summarized in Table 2.

**Table 2.** Evaluation endpoints and interpretation scope.

| **Endpoint family** | **Metrics** | **Primary interpretation** | **Interpretation scope** |
|---|---|---|---|
| Classification | AUC; average precision; confusion-matrix metrics | Sequence-level benign/malignant discrimination | Retrospective diagnostic performance, not prospective clinical performance |
| Report generation | Entropy; cosine similarity; BLEU; ROUGE-L; diversity | Computational behavior of generated structured reports | Text-level evaluation, not expert-adjudicated clinical correctness |
| Efficiency | Peak memory; inference time | Computational burden during inference | Tested configuration, not general deployment performance |

*Note. Endpoint families were evaluated separately because diagnostic classification, generated-report behavior, and computational efficiency reflect distinct aspects of the colonoscopy image-sequence vision-language framework.*

## Results

### Classification performance across pooled and dataset-level evaluations

The pooled classification analysis showed higher diagnostic discrimination for MIL than for frame sampling. In the receiver operating characteristic analysis, AUC increased from 0.838 with Sampling to 0.914 with MIL (Figure 3A). A similar pattern was observed in the precision-recall analysis, where AP increased from 0.573 with Sampling to 0.757 with MIL (Figure 3B).

**Figure 3.**
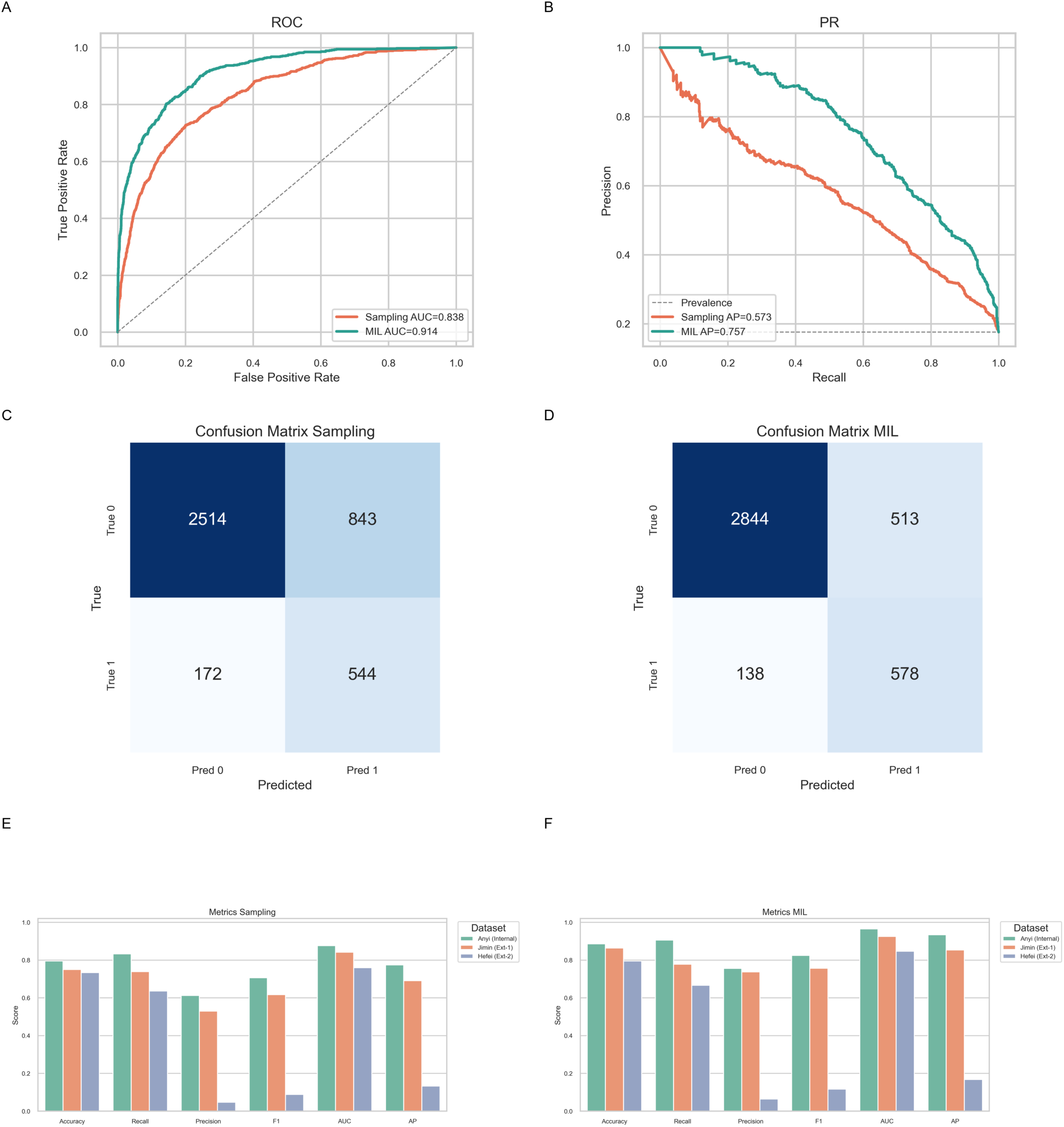
Classification performance of Sampling and MIL strategies. **(A)** Pooled ROC curves for Sampling and MIL. **(B)** Pooled precision-recall curves. **(C)** Confusion matrix for Sampling. **(D)** Confusion matrix for MIL. **(E)** Classification metrics across Anyi, Jimin, and Hefei for Sampling. **(F)** Classification metrics across Anyi, Jimin, and Hefei for MIL.

The pooled confusion matrices showed corresponding changes at the evaluation-unit level. Compared with frame sampling, MIL reduced false positives from 843 to 513, increased true positives from 544 to 578, and reduced false negatives from 172 to 138 (Figure 3C,D). Together, these findings indicate that the MIL strategy was associated with a more favorable classification profile in the retrospective pooled evaluation.

Dataset-level analyses across Anyi, Jimin, and Hefei showed broadly consistent separation between Sampling and MIL, while performance differences remained across evaluation datasets. Under frame sampling, performance varied across the internal and external evaluation datasets, with lower precision, F1, and AP in Hefei than in Anyi and Jimin (Figure 3E). With MIL, the dataset-level metrics generally shifted upward for Anyi and Jimin, and AUC and AP were also higher for Hefei than under Sampling, although Hefei continued to show lower precision, F1, and AP than the other dataset labels (Figure 3F). These results provide dataset-level evidence within the predefined evaluation labels, while broader generalizability requires further protocol-complete external evaluation.

### Report-generation metrics across VLM backbones

Computational report-generation performance was evaluated across five VLM backbones: glm4.1-9b, internvl3.5-8b, minicpmv4.5, ovis2.5-9b, and qwen3-8b. For each backbone, Sampling, MIL, and MIL+SFT were compared using computational text-generation metrics, including entropy, cosine similarity, BLEU, ROUGE-L, and diversity (Figure 4A, Figure 4B, Figure 4C, Figure 4D, and Figure 4E).

**Figure 4.**
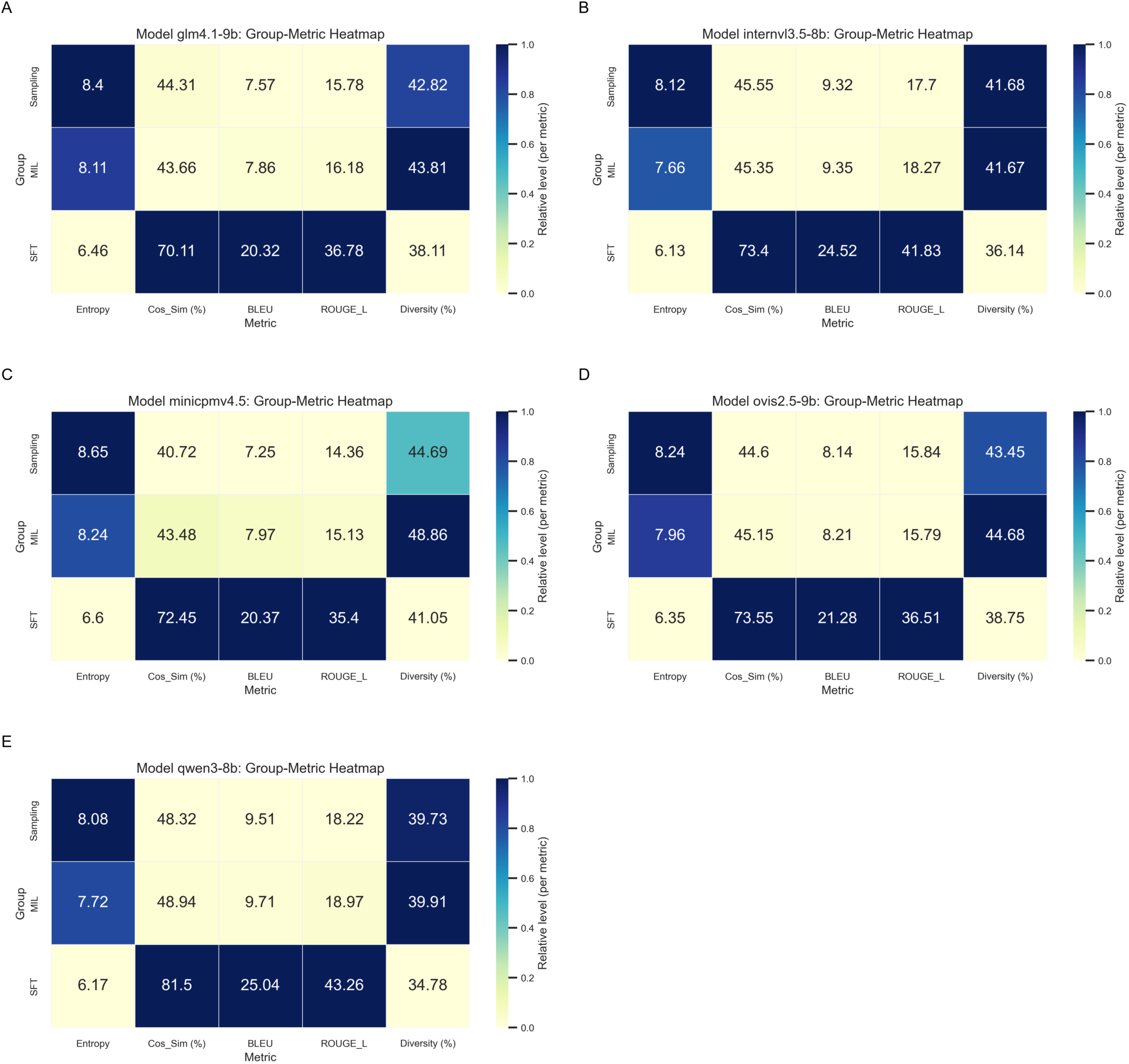
Model-level report-generation metrics across VLM backbones. **(A)** Metric heatmap for glm4.1-9b. **(B)** Metric heatmap for internvl3.5-8b. **(C)** Metric heatmap for minicpmv4.5. **(D)** Metric heatmap for ovis2.5-9b. **(E)** Metric heatmap for qwen3-8b.

Across the model-level heatmaps, MIL generally showed lower entropy than Sampling while preserving or modestly improving lexical and semantic alignment metrics in several backbones. This pattern was seen across glm4.1-9b, internvl3.5-8b, minicpmv4.5, ovis2.5-9b, and qwen3-8b, although the magnitude of change differed by model (Figure 4A–E). These findings characterize computational report-generation behavior and were interpreted as complementary to, rather than a substitute for, clinical review.

MIL+SFT showed stronger lexical or semantic metric alignment in the heatmaps, with higher cosine similarity, BLEU, and ROUGE-L values than Sampling or MIL in the displayed model comparisons (Figure 4A–E). At the same time, MIL+SFT was accompanied by lower entropy and lower diversity across the same model panels. This trade-off suggests closer alignment to reference text at the metric level, but it requires cautious interpretation because overlap-based and embedding-based metrics do not replace expert assessment of report accuracy, clinical appropriateness, or safety.

### Cross-dataset report-generation patterns

Cross-dataset report-generation analyses compared frame sampling, MIL, and MIL+SFT across the Anyi, Jimin, and Hefei evaluation datasets. The evaluated computational text-generation endpoints included entropy, cosine similarity, BLEU, ROUGE-L, and diversity, shown respectively in Figure 5A, Figure 5B, Figure 5C, Figure 5D, and Figure 5E.

**Figure 5.**
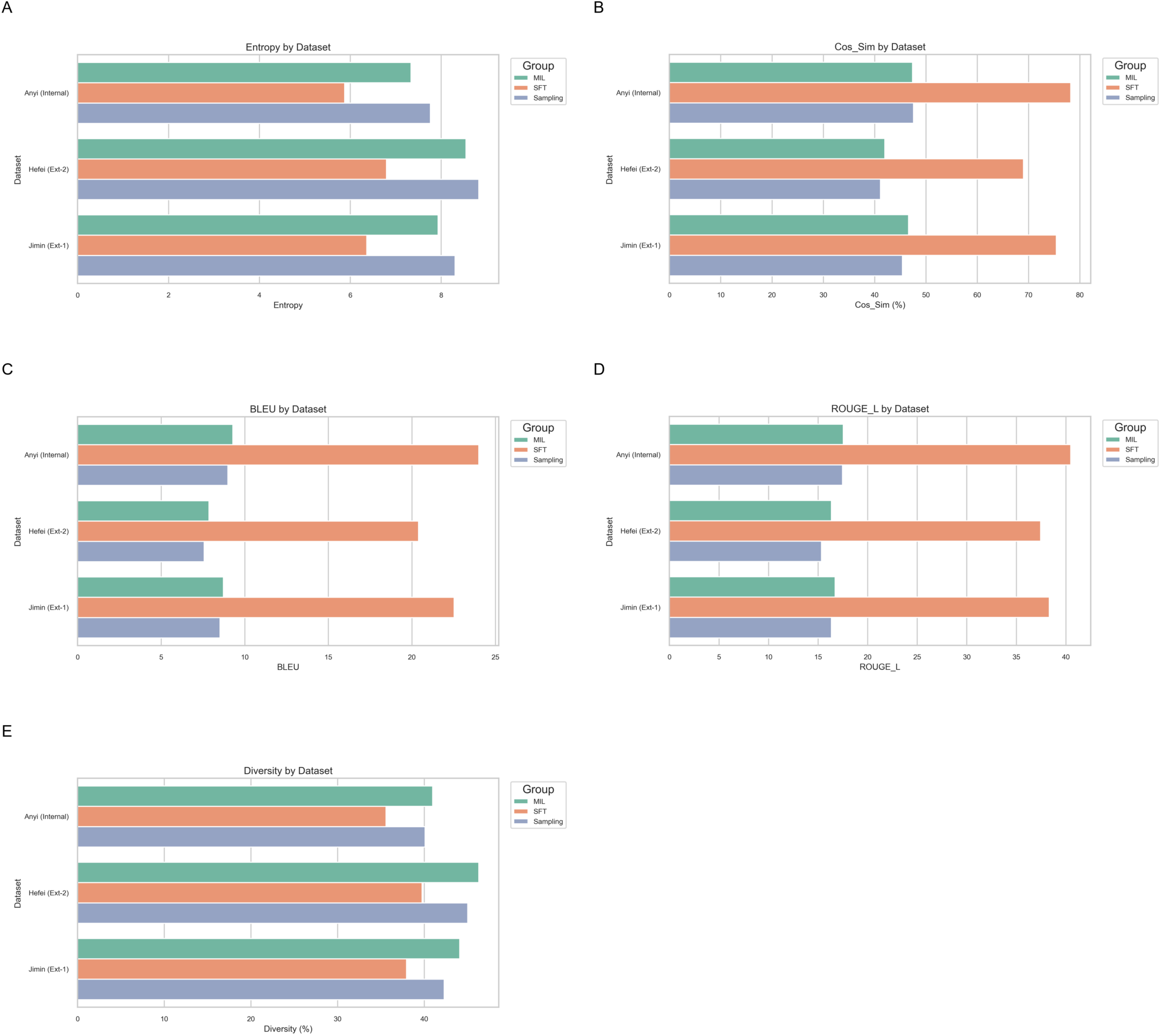
Cross-dataset report-generation metric patterns. **(A)** Entropy across Anyi, Jimin, and Hefei. **(B)** Cosine similarity across datasets. **(C)** BLEU across datasets. **(D)** ROUGE-L across datasets. **(E)** Diversity across datasets.

Across the dataset labels, MIL generally showed lower entropy than Sampling and maintained higher diversity than MIL+SFT (Figure 5A,E). For cosine similarity, BLEU, and ROUGE-L, MIL showed modest alignment changes relative to Sampling, whereas MIL+SFT showed consistently higher alignment metrics across the dataset labels (Figure 5B–D).

The MIL+SFT pattern combined lower entropy with higher cosine similarity, BLEU, and ROUGE-L, but also showed lower diversity than MIL across Anyi, Jimin, and Hefei (Figure 5A–E). These findings define cross-dataset computational report-generation patterns and motivate subsequent expert review and protocol-complete external evaluation.

### Runtime and memory comparison

Efficiency was evaluated by comparing peak memory and inference time between Sampling and MIL across the tested VLM backbones. Sampling used 29.61 (1.44) GB of peak memory, whereas MIL used 25.63 (1.31) GB. Mean inference time was 25.46 (6.25) s for Sampling and 7.04 (1.63) s for MIL (Figure 6).

**Figure 6.**
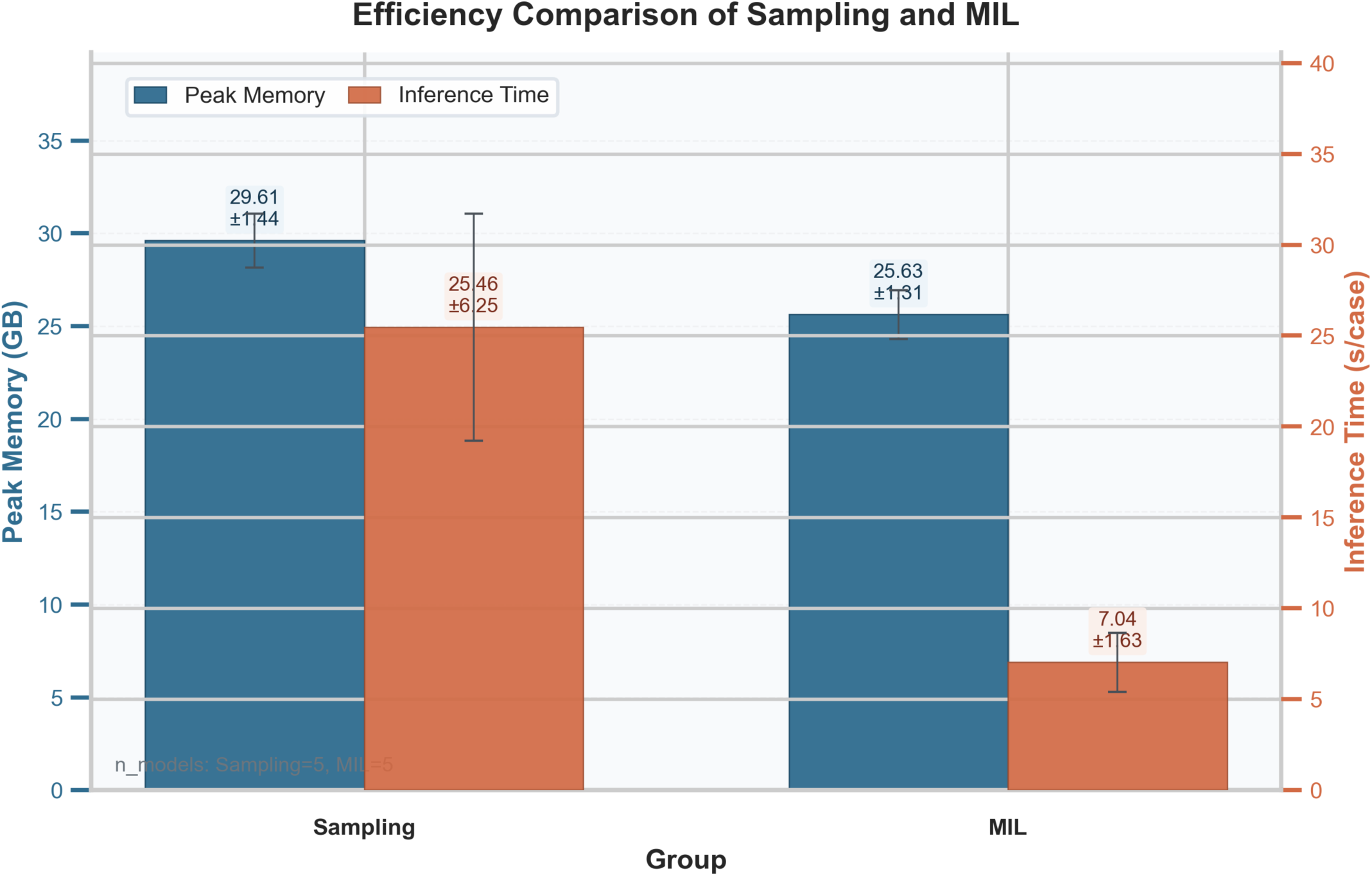
Inference memory and runtime comparison. Peak memory and inference time for Sampling and MIL across the tested VLM backbones.

The observed differences indicate lower memory use and shorter inference time for MIL in the tested comparison. These efficiency findings are specific to the evaluated configuration and provide a basis for future protocol-standardized runtime assessment across hardware environments and clinical workflow settings.

Together, the classification and efficiency analyses showed that MIL-based visual selection improved the principal pooled diagnostic metrics while reducing the visual inference burden in the tested configuration.

## Discussion

In this retrospective evaluation of a colonoscopy image-sequence vision-language diagnostic framework, MIL-based visual selection was associated with more favorable pooled classification performance than Sampling, including higher AUC and average precision and a confusion-matrix profile with fewer false-positive and false-negative evaluation units. The report-generation analyses showed consistent computational metric patterns across VLM backbones and evaluation datasets, with MIL and MIL+SFT providing a basis for comparing visual selection and fine-tuning strategies. The efficiency analysis further showed lower peak memory and shorter inference time for MIL in the tested comparison. Together, these findings support the methodological premise that compact, diagnostically informative visual evidence can contribute to classification, generated-report metrics, and computational efficiency, while preserving a clear distinction among these endpoint families. This integrated pattern is important because sequence-level diagnosis and report generation place different demands on the same visual evidence-selection step.

The clinical relevance of this approach lies in the structure of colonoscopy image sequences. Unlike single-image classification tasks, colonoscopy examinations contain many frames with variable quality, repeated views, motion artifacts, and non-lesion content. Prior colonoscopy AI evidence has primarily centered on computer-aided detection or optical diagnosis, with meta-analytic evidence supporting detection-oriented endpoints in defined settings.^24^ Detection support, however, is not equivalent to sequence-level benign/malignant assessment or structured diagnostic reporting. Studies comparing AI systems with clinicians have highlighted recurring limitations in design, reporting, and claims,^25^ and external validation studies in medical imaging often show performance changes across datasets.^26^ Accordingly, the present results position the framework as a retrospective computational evaluation of sequence-level visual selection rather than a prospective clinical assessment.

Methodologically, the dual-stream MIL bottleneck addresses a central property of colonoscopy sequences: diagnostically relevant evidence may be sparse and unevenly distributed across frames. Attention-based MIL provides a way to learn bag-level predictions when only a subset of instances is informative,^21^ and dual-stream MIL combines critical-instance scoring with bag-level aggregation.^22^ Related weakly supervised medical-imaging studies have shown that MIL-style learning can support prediction from large image collections without dense region-level annotations.^27,28^ In the present framework, critical-instance selection, attention-based aggregation, and Top-K retention together form a visual bottleneck before VLM inference. This design can be interpreted as reducing weakly informative context while preserving high-scoring visual evidence, although the selected instances should not be treated as clinician-validated explanations without dedicated expert review.

The report-generation results require a distinct interpretation from the classification results. Medical report-generation systems provide a route for connecting visual evidence with diagnostic language, but automated text metrics capture only selected aspects of generated output. Entropy summarizes distributional uncertainty in generated text, cosine similarity reflects embedding-level semantic proximity, and BLEU and ROUGE-L measure lexical or sequence overlap. Improvements in these metrics may indicate closer computational alignment with reference reports, but they do not establish factual completeness, clinical correctness, or absence of hallucinated content. Prior work on factual correctness in medical report generation and recent expert evaluations of VLM-generated radiology reports underscore that generated medical text requires clinician assessment, error categorization, and context-specific review beyond automated metrics.^18,29^ Accordingly, the generation results are most appropriately viewed as computational endpoint patterns that motivate further report-level validation.

The efficiency findings are relevant to model feasibility but remain bounded by the tested configuration. Transformer-based multimodal systems can incur substantial computational cost when long visual inputs are represented as many tokens or features. Learned visual token selection has been proposed as one route to reduce redundant visual input while preserving task-relevant content.^20^ In this study, MIL-based Top-K retention served a similar practical role by limiting the visual evidence passed forward. The observed reductions in peak memory and inference time are therefore consistent with the rationale for visual bottlenecking, but they should not be generalized to all hardware environments, VLM backbones, or clinical workflows without protocol-complete efficiency testing.

Several limitations define the appropriate scope of the present findings. The evaluation was retrospective, and Anyi, Jimin, and Hefei were analyzed as evaluation datasets rather than fully characterized clinical-site cohorts. The analysis was conducted at the evaluation-unit level; future work should incorporate patient-level linkage where permitted by data governance, together with demographic, pathological, lesion-level, and center-level case-mix descriptors to support subgroup and applicability analyses. Classification uncertainty would also be strengthened by confidence intervals, formal statistical comparisons, calibration assessment, and decision-curve analysis. In addition, expert review of generated reports and physician-reader studies will be needed to assess clinical acceptability, error modes, and potential workflow value. Finally, text-generation endpoints remain indirect computational measures, and runtime and memory measurements should be replicated under protocol-standardized hardware and inference settings. These considerations are consistent with broader guidance emphasizing transparent reporting, external validation, bias and applicability assessment, early clinical evaluation, and diagnostic-accuracy standards for AI systems.^30–33^

Overall, the findings support MIL-based visual bottlenecking as a promising strategy for colonoscopy image-sequence vision-language modeling. By selecting a compact set of informative visual features before VLM inference, the framework provides a common evidence-selection pipeline for classification, structured report generation, and efficiency-oriented evaluation. Its clinical value should be established through protocol-complete external validation, expert report assessment, pathology-grounded error analysis, and prospective workflow studies with clearly specified use cases.

## Conclusions

In this retrospective colonoscopy image-sequence evaluation, MIL-based visual bottlenecking was associated with improved pooled classification metrics, more favorable confusion-matrix patterns, distinct computational report-generation patterns, and lower memory use and inference time. These findings suggest that compact visual evidence selection before language-model inference may be useful for colonoscopy sequence-level vision-language modeling, particularly when diagnostic classification and structured report generation are evaluated within a shared framework. The study supports treating classification performance, generated-report metrics, and computational efficiency as related but distinct endpoint families. Further clinical translation will require protocol-complete external validation, expert assessment of generated reports, pathology-grounded error analysis, and prospective workflow evaluation.

## Acknowledgements

Not applicable.

## Author Contributions

Tong Wu: Conceptualization; Methodology; Formal analysis; Writing – original draft. Zhenxing Cheng: Conceptualization; Methodology; Writing – review & editing; Supervision. Weijia Zhai: Investigation; Data curation; Formal analysis. All authors read and approved the final manuscript. ZC is the guarantor and takes responsibility for the integrity of the work as a whole.

## Statements and Declarations

### Ethical considerations

This study was approved by the Medical Research Ethics Committee of the First Affiliated Hospital of University of Science and Technology of China (Anhui Provincial Hospital) (approval no. 2025KY580; approved 26 November 2025) and was conducted in accordance with the Declaration of Helsinki (as revised in 2013). The study was a retrospective evaluation of existing de-identified colonoscopy images and involved no prospective patient recruitment, intervention, or biospecimen collection.

## Consent to participate

Written informed consent was obtained from all participants in accordance with the approved protocol.

## Consent for publication

The colonoscopy images presented in this article contain no identifiable patient features, and the written informed consent obtained from the participants covers publication of these images.

## Data availability

The colonoscopy image datasets analysed during the current study are not publicly available, because public deposition of the image data is not permitted under the terms of the ethics approval (no. 2025KY580) or of the informed consent obtained from participants. De-identified data supporting the findings of this study are held at the participating centres and are available from the corresponding author on reasonable request, subject to approval by the approving ethics committee and to a data-transfer agreement with the participating institutions. The analysis code is available from the corresponding author on reasonable request.

## Use of AI

No generative artificial intelligence or AI-assisted technology was used in the writing or editing of this manuscript. The artificial-intelligence and machine-learning methods described above are the subject of the research rather than tools used for manuscript preparation.

